# Association between sleep quality, recovery strategies, training load and low back pain in powerlifters: A cross-sectional study

**DOI:** 10.64898/2026.12.21.26371179

**Authors:** Shruthi Manoharan, Vinodhkumar Ramalingam, S Heera, Albert Anand Udhaya Kumar, Watson Arulsingh, Vanitha Jayakumar

## Abstract

Low back pain is common among powerlifters, but its relationships with sleep, recovery and training exposure have rarely been examined together. This cross-sectional study examined the associations of sleep quality, perceived recovery, recovery strategy use and training characteristics with low back pain intensity in recreational and competitive powerlifters. Powerlifters aged 18–40 years in Tamil Nadu, India, completed a web-based questionnaire between October 2025 and January 2026. The questionnaire combined the Pittsburgh Sleep Quality Index, the Perceived Recovery Status scale, a session rating of perceived exertion, the Numeric Pain Rating Scale and structured questions on training frequency, session duration, lifts performed and recovery strategies. Associations were tested with chi-square tests and Cramér’s V, with false discovery rate correction across 16 comparisons and a sensitivity analysis for outcome misclassification. Of 401 respondents, 390 were eligible. Poor sleep quality (global score >5) was present in 79.2% of participants, and 26.4% reported severe low back pain. After correction, low back pain intensity remained associated with sleep quality (q = 0.042) and session duration (q = 0.007). Poor sleepers had higher odds of severe low back pain (odds ratio 3.06, 95% confidence interval 1.51–6.19), and the association with session duration was non-linear. Associations with weekly training frequency and regular deadlift training were nominally significant but did not survive correction. Recovery strategy use, perceived recovery, perceived exertion and calculated training load were not associated with pain intensity. All effect sizes were small (Cramér’s V 0.13–0.18). Poor sleep and longer training sessions accompany more severe low back pain in powerlifters, but the cross-sectional, self-reported design precludes causal inference. Brief sleep screening may be worth including in the assessment of powerlifters with low back pain, and prospective studies with repeated load monitoring and multivariable modeling are needed.

## Introduction

Low back pain (LBP), conventionally defined as pain between the twelfth ribs and the inferior gluteal folds with or without referral into the leg [1], is the leading cause of years lived with disability worldwide and affected an estimated 619 million people in 2020 [2]. Athletes are not exempt. Across sports, the 12-month prevalence of LBP is roughly one in two, and a previous episode, high training volume, periods of load increase and years of exposure to the sport recur as risk factors [3,4].

Powerlifting is contested over three lifts, the back squat, bench press and deadlift, each trained with heavy submaximal and maximal loads several times a week [5]. Injury incidence appears modest when injury is defined as time lost from training, at about 1.0–4.4 injuries per 1000 h, but prevalence is much higher when injury is defined as pain that alters training [6,7]. Most injured powerlifters keep training with modified sessions rather than stopping, so time-loss surveillance misses much of the problem [8]. About one in four powerlifters reports LBP, and more than one-third of powerlifting injuries involve the lower back [9]. Mechanistic studies of trunk muscle activity, lumbopelvic movement control and lifting technique have produced inconsistent differences between lifters with and without pain [10–12], and recent work points to abrupt changes in training exposure as a more consistent correlate of deadlift-related back injury [13].

Sleep and recovery are plausible but under-examined contributors. Athletes often sleep poorly [14], and there are several reasons to expect this in powerlifters. Many recreational lifters train in the evening after work or study, and late, high-intensity sessions together with the stimulant-containing pre-training products commonly used in strength sports can delay sleep onset; evening caffeine intake is consistently followed by poorer self-reported sleep-in athletes [14,15]. Heavy training also adds physiological and psychological load that has to be absorbed during sleep, and pain itself disturbs sleep, so lifters with a painful back may sleep worse because of their symptoms [14,16]. In clinical populations, sleep disturbance is common among people with LBP, accompanies greater pain and changes in step with pain and disability over time [17–19], and poorer sleep at baseline has been associated with higher future pain intensity and slower recovery, although the certainty of this evidence is low [20]. Poorly managed training load is regarded as a major modifiable risk factor for injury [21,22].

In powerlifters, despite the considerable physical and physiological demands of heavy strength training, the relationships between training exposure, sleep quality and recovery practices, including nutritional supplementation, remain insufficiently explored. Existing studies have mostly examined these factors one at a time, and few have combined validated measures of sleep and recovery with training-related variables in the same athletes [3,6,7]. This fragmented evidence limits understanding of how these interconnected factors relate to LBP and supports an integrated assessment of their associations. This study therefore examined the associations of sleep quality, perceived recovery status, recovery strategy use, perceived exertion, calculated training load and training characteristics with LBP intensity in recreational and competitive powerlifters, using a single web-based questionnaire. We hypothesized that poorer sleep quality, poorer perceived recovery and greater training exposure would be associated with more severe LBP.

## Materials and methods

### Study design and setting

This was a cross-sectional, web-based survey reported in accordance with the Strengthening the Reporting of Observational Studies in Epidemiology (STROBE) statement and the Checklist for Reporting Results of Internet E-Surveys (CHERRIES) [23,24] (S2 and S3 Files). Data were collected between 18 October 2025 and 19 January 2026 from powerlifters training in gyms, fitness centers and powerlifting clubs in and around Tamil Nadu, India.

### Ethics statement

The study was reviewed and approved with modifications by the Institutional Scientific Review Board of SIMATS College of Physiotherapy, Saveetha Institute of Medical and Technical Sciences, Chennai, India (ISRB No. 026/10/2025/ISRB/UGSR/SCPT; 16 October 2025), before data collection began, and was conducted in accordance with the Declaration of Helsinki. Informed consent was obtained electronically. The ISRB approved the distribution and administration of the web-based questionnaire through social media and messaging platforms. The first page of the Google Forms questionnaire presented an information statement describing the purpose of the study, the procedures, the expected completion time, voluntary participation, anonymity and the right to withdraw, and only participants who selected “I agree to participate” could proceed. No names, e-mail addresses or other identifying information were collected, and no incentives were offered. The questionnaire combined established outcome measures of sleep quality, perceived recovery, perceived exertion and pain intensity with researcher-developed questions on training exposure and recovery practices. Written permission to use the PSQI was obtained from its copyright holder, and the Borg CR10 Scale® was used under a license from Borg Perception AB; the other established instruments were used as published, with citation of their original sources.

### Participants

Participants were eligible if they were aged 18–40 years, currently trained the squat, bench press and deadlift, had at least 6 months of continuous powerlifting training, and trained recreationally or competitively. Level of participation was self-classified: respondents chose “recreational” or “competitive” in answer to a single question, and no formal definition, such as competition history or federation membership, was applied. Exclusion criteria were pregnancy, lumbar or other spinal surgery within the previous 12 months, a diagnosed neurological disorder affecting the spine or lower limbs, an acute low back injury that prevented normal training, a diagnosed sleep disorder, and an incomplete questionnaire. Participants were recruited by convenience sampling. The survey link was distributed through gym owners and coaches, powerlifting communities and social media and messaging applications (Instagram and WhatsApp), and was open to anyone who received it; eligibility was applied at screening. All eligibility information, including training history, was self-reported in a single questionnaire session. Because the study was cross-sectional, participants were not followed up, and training history was not verified against training logs or coaches’ records.

### Sample size

The minimum sample size was calculated with Cochran’s formula for an unknown proportion, n₀ = Z²p(1 − p)/e², with Z = 1.96, p = 0.5 and e = 0.05, giving 385 participants [25].

### Questionnaire

The questionnaire was administered with Google Forms (Google LLC, Mountain View, CA, USA) and took about 10–15 min to complete. It had seven sections: participant information and consent; demographics; training characteristics; training load; recovery status and strategies; sleep quality; and LBP. All instrument items were mandatory, and respondents could not return to earlier sections to change their answers. The researcher-developed items (demographics, training characteristics, recovery strategies and the LBP screening question) were reviewed by an expert panel in sports physiotherapy and research methodology for relevance, clarity, simplicity and appropriateness; their reliability was not tested. The content and response options of every item are given in S1 File. Written permission to use the Pittsburgh Sleep Quality Index (PSQI) was obtained from its copyright holder (University of Pittsburgh). The Borg CR10 Scale® was used under a license from Borg Perception AB, Åkersberga, Sweden (license agreement 1WBOX1K; student usage category, no fee). The remaining scales were used as published, with citation of their original sources. Because item content, recall periods and response options were unchanged, the web versions of the established scales can be expected to give scores equivalent to their paper versions [26,27], although equivalence was not tested in this study.

### Sleep quality

Sleep quality over the previous month was assessed with the 19-item PSQI, which yields seven component scores (0–3 each) and a global score of 0–21 [28]. Global scores >5 were classified as poor sleep quality and scores ≤5 as good sleep quality [28,29].

### Recovery status and recovery strategies

Perceived recovery was rated on the 11-point Perceived Recovery Status (PRS) scale, from 0 (very poorly recovered/extremely fatigued) to 10 (fully recovered/highly energetic) [30]. Ratings were classified as poor (0–3), moderate (4–6) or good (7–10) recovery, following the verbal anchors of the scale at 0–2, 4–6 and 8–10 [30,31]. Participants also selected the recovery strategies they routinely used after training from a list of 11 options (stretching, foam rolling, massage, active recovery, ice bath or cryotherapy, heat therapy, mobility exercises, compression garments, physiotherapy, sleep extension and nutritional supplementation) and reported how often they used recovery strategies.

### Perceived exertion and training load

Participants rated the average intensity of their powerlifting sessions over the previous month on the Borg category-ratio 10 scale (CR-10; Borg CR10 Scale®, Borg Perception AB, Åkersberga, Sweden) (0 = rest; 10 = maximal exertion) and reported the average session duration in minutes. Perceived exertion was classified as weak (1–3), moderate (4–6) or high (7–10). Internal training load was calculated as the CR-10 rating multiplied by session duration, in arbitrary units (AU), following the session rating of perceived exertion method [32,33], and grouped as 0–299, 300– 599, 600–899 and ≥900 AU. Because a single retrospective rating was used rather than a rating after each session, this value approximates the original method.

### Training characteristics

Participants reported their powerlifting experience, training days per week (1–2, 3–4, 5–6 or >6), usual session duration (<60, 60–90, 90–120 or >120 min) and the lifts they performed regularly (squat, bench press and deadlift; more than one response permitted). Sex was self-reported as male or female; age, height and body mass were self-reported and grouped for analysis.

### Low back pain

Participants were asked whether they had experienced pain or discomfort between the lower rib margin and the gluteal folds during the previous 12 months and/or the previous 7 days, and rated their average pain intensity over the previous 7 days on the 0–10 Numeric Pain Rating Scale (NPRS) [34]. Pain intensity was classified as mild (1–3), moderate (4–6) or severe (7–10). Participants who reported no LBP on the screening question were retained in the lowest category, which is therefore labeled no or mild pain (NPRS 0–3).

### Data screening

Responses were exported to a spreadsheet, assigned anonymous identifiers and screened against the eligibility criteria, with the reason for each exclusion recorded. Records were checked for out-of-range values and internal inconsistencies, and verifiable data-entry errors were corrected against the raw export. A composite response indicating that all three lifts were performed regularly could not be reconciled with the responses for the individual lifts and was excluded from analysis. Missing values were not imputed.

### Statistical analysis

Descriptive statistics are reported as frequencies and percentages. Associations between each of 16 exposures and LBP intensity (no or mild, moderate, severe) were tested with Pearson’s chi-square test, and Cramér’s V was calculated as the effect size. Expected cell counts were inspected; where more than 20% of cells had expected counts below 5, adjacent categories were merged (training load ≥900 AU and powerlifting experience) [35]. For the binary exposures that were nominally significant, odds ratios (ORs) with 95% confidence intervals (CIs) were calculated for severe pain (NPRS 7–10) versus not severe pain. Statistical significance was set at p < 0.05. Analyses were performed in IBM SPSS Statistics (IBM Corp., Armonk, NY, USA) and Python 3.13 with SciPy 1.18 and stats models 0.15.

Three analyses were added during manuscript preparation and were not prespecified. First, p-values were adjusted across the 16 tests with the Benjamini–Hochberg false discovery rate procedure (q-values), with the Holm procedure as a conservative check [36,37]. Second, ORs were calculated as described above. Third, a sensitivity analysis examined the effect of retaining the 18 participants who reported no LBP in the lowest pain category: the four nominally significant chi-square tests were recomputed after removing these participants under every possible allocation across exposure groups, and the range of p-values is reported. The analysis script is provided in S5 File, and the aggregate contingency tables underlying the main results in S1 Table.

## Results

### Participants

The survey received 401 responses. Eleven were excluded: three respondents reported a diagnosed sleep disorder, two were pregnant, four did not meet the training-experience criteria and two questionnaires were incomplete, leaving 390 participants for analysis (Fig 1). Age was not reported by four participants (1.0%), so age-related analyses used 386 participants; all other variables were complete.

**Fig 1.**
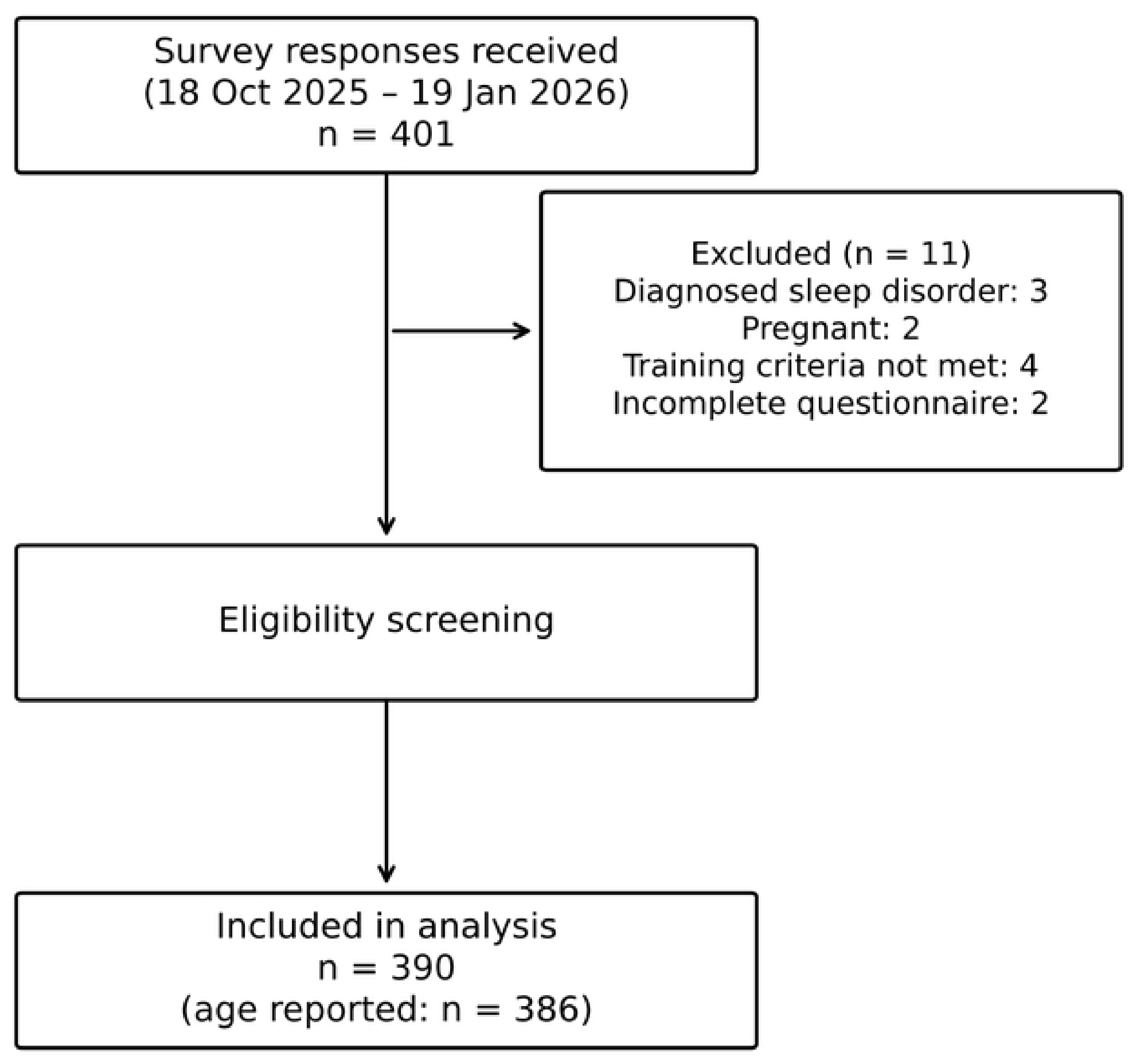
Participant flow. Number of survey responses received, responses excluded at eligibility screening with reasons, and participants included in the analysis.

### Participant characteristics

Women made up 56.4% of the sample, and 59.0% of participants trained recreationally (Table 1). Most lifters trained 3–4 days (36.4%) or 5–6 days (32.1%) per week, and sessions most often lasted 60–90 min (37.9%) or 90–120 min (34.9%). Asked which lifts they performed regularly, 54.4% selected the squat, 47.7% the deadlift and 44.9% the bench press.

**Table 1.** Participant characteristics (n = 390).

| **Variable** | **Category** | **n** | **%** |
|---|---|---|---|
| Age (years)<sup>a</sup> | 18–24 | 131 | 33.6 |
|  | 25–29 | 99 | 25.4 |
|  | 30–34 | 93 | 23.8 |
|  | 35–40 | 63 | 16.2 |
|  | Not reported | 4 | 1.0 |
| Sex | Male | 170 | 43.6 |
|  | Female | 220 | 56.4 |
| Height (cm) | <150 | 44 | 11.3 |
|  | 150–159.9 | 112 | 28.7 |
|  | 160–169.9 | 147 | 37.7 |
|  | ≥170 | 87 | 22.3 |
| Body mass (kg) | <60 | 89 | 22.8 |
|  | 60–69.9 | 80 | 20.5 |
|  | 70–79.9 | 80 | 20.5 |
|  | ≥80 | 141 | 36.2 |
| Level of participation | Recreational | 230 | 59.0 |
|  | Competitive | 160 | 41.0 |
| Powerlifting experience | <1 year | 70 | 17.9 |
|  | 1 year | 118 | 30.3 |
|  | 2 years | 130 | 33.3 |
|  | >2 years | 72 | 18.5 |
| Training days per week | 1–2 | 70 | 17.9 |
|  | 3–4 | 142 | 36.4 |
|  | 5–6 | 125 | 32.1 |
|  | >6 | 53 | 13.6 |
| Session duration (min) | <60 | 59 | 15.1 |
|  | 60–90 | 148 | 37.9 |
|  | 90–120 | 136 | 34.9 |
|  | >120 | 47 | 12.1 |
| Lifts performed regularly<sup>b</sup> | Squat | 212 | 54.4 |
|  | Bench press | 175 | 44.9 |
|  | Deadlift | 186 | 47.7 |

Values are numbers (percentages) of participants.
<sup>a</sup> Age was not reported by four participants.
<sup>b</sup> More than one response was permitted, so percentages do not sum to 100%; a composite all-three-lifts response was excluded because it could not be reconciled with the individual-lift responses.

### Sleep, recovery, training load and low back pain

Poor sleep quality was present in 79.2% of participants (Table 2). In the lowest pain category were 37.4% of participants, 36.2% reported moderate pain and 26.4% reported severe pain; 18 participants (4.6%) answered no to the LBP screening question. Most participants (67.2%) reported high exertion. Perceived recovery was moderate in 43.3%, poor in 32.6% and good in 24.1%. Recovery strategies were used rarely by 45.1%, sometimes by 32.6% and never by 22.3%; nutritional supplementation (60.8%), massage (56.4%) and stretching (46.9%) were selected most often. Calculated training load was 0–299 AU for 36.2% of participants and 900 AU or more for 8.7%.

**Table 2.**
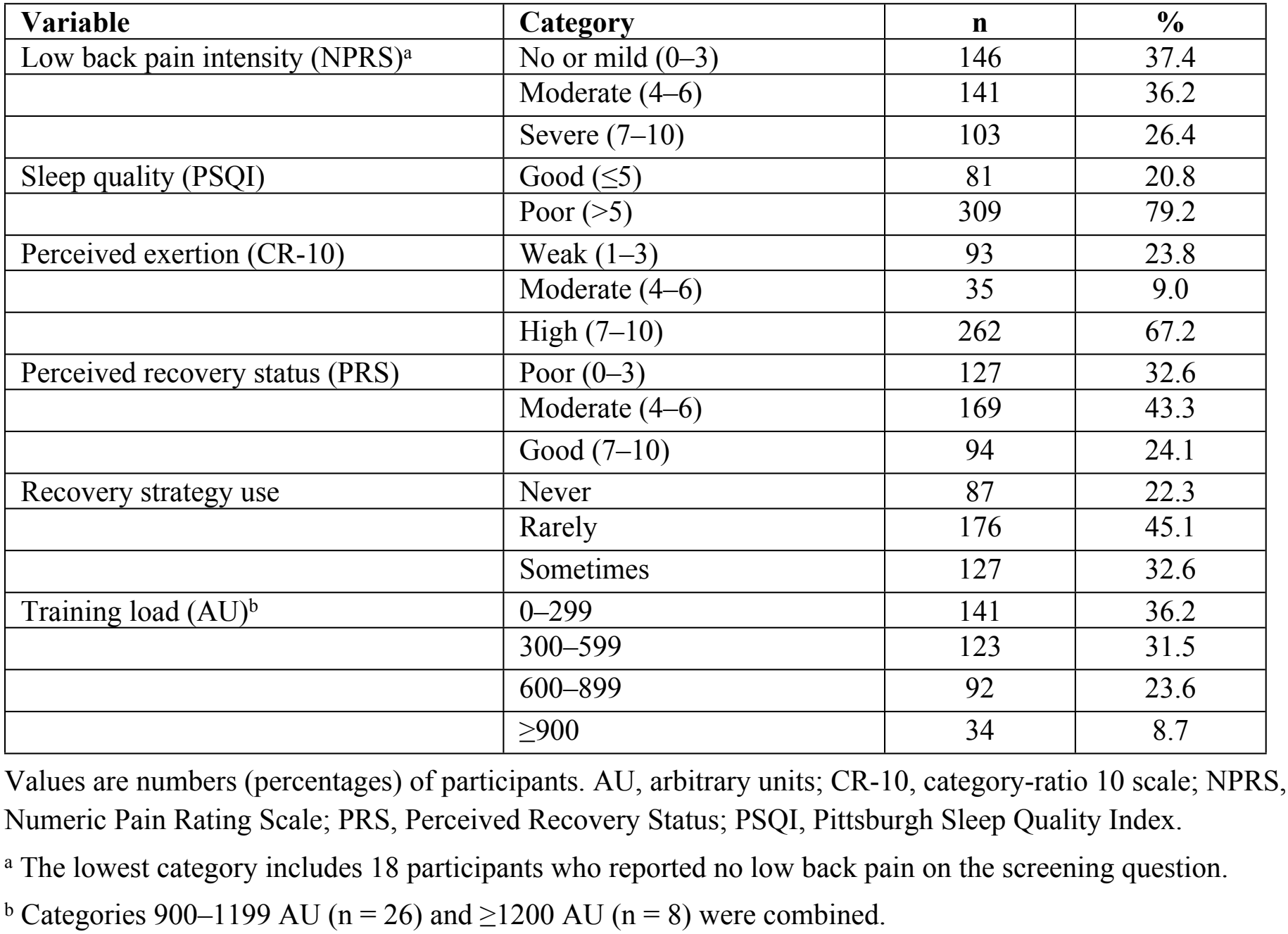
Sleep quality, recovery, exertion, training load and low back pain (n = 390).

| **Variable** | **Category** | **n** | **%** |
|---|---|---|---|
| Low back pain intensity (NPRS)<sup>a</sup> | No or mild (0–3) | 146 | 37.4 |
|  | Moderate (4–6) | 141 | 36.2 |
|  | Severe (7–10) | 103 | 26.4 |
| Sleep quality (PSQI) | Good (≤5) | 81 | 20.8 |
|  | Poor (>5) | 309 | 79.2 |
| Perceived exertion (CR-10) | Weak (1–3) | 93 | 23.8 |
|  | Moderate (4–6) | 35 | 9.0 |
|  | High (7–10) | 262 | 67.2 |
| Perceived recovery status (PRS) | Poor (0–3) | 127 | 32.6 |
|  | Moderate (4–6) | 169 | 43.3 |
|  | Good (7–10) | 94 | 24.1 |
| Recovery strategy use | Never | 87 | 22.3 |
|  | Rarely | 176 | 45.1 |
|  | Sometimes | 127 | 32.6 |
| Training load (AU)<sup>b</sup> | 0–299 | 141 | 36.2 |
|  | 300–599 | 123 | 31.5 |
|  | 600–899 | 92 | 23.6 |
|  | ≥900 | 34 | 8.7 |

Values are numbers (percentages) of participants. AU, arbitrary units; CR-10, category-ratio 10 scale; NPRS, Numeric Pain Rating Scale; PRS, Perceived Recovery Status; PSQI, Pittsburgh Sleep Quality Index.
<sup>a</sup> The lowest category includes 18 participants who reported no low back pain on the screening question.
<sup>b</sup> Categories 900–1199 AU (n = 26) and ≥1200 AU (n = 8) were combined.

### Associations with low back pain intensity

Four exposures reached nominal significance (Table 3). Sleep quality was associated with pain intensity (χ² = 10.511, df = 2, p = 0.005, Cramér’s V = 0.164): severe pain was reported by 30.1% of poor sleepers and 12.3% of good sleepers (Fig 2A), corresponding to an OR for severe LBP of 3.06 (95% CI 1.51–6.19). Session duration was associated with pain intensity (χ² = 24.392, df = 6, p < 0.001, V = 0.177), but the pattern was non-linear: severe pain was reported by 16.9% (<60 min), 33.1% (60–90 min), 17.6% (90–120 min) and 42.6% (>120 min) of participants (Fig 2B). Weekly training frequency (χ² = 13.286, df = 6, p = 0.039, V = 0.131; Fig 2C) and regular deadlift training (χ² = 6.727, df = 2, p = 0.035, V = 0.131; OR 1.78, 95% CI 1.13–2.81; Fig 2D) were also nominally associated with pain. Severe pain was reported by 40.0% of lifters training 1–2 days per week, 22.5% at 3–4 days, 21.6% at 5–6 days and 30.2% at more than 6 days, and by 32.3% of those who performed the deadlift regularly compared with 21.1% of those who did not.

**Fig 2.**
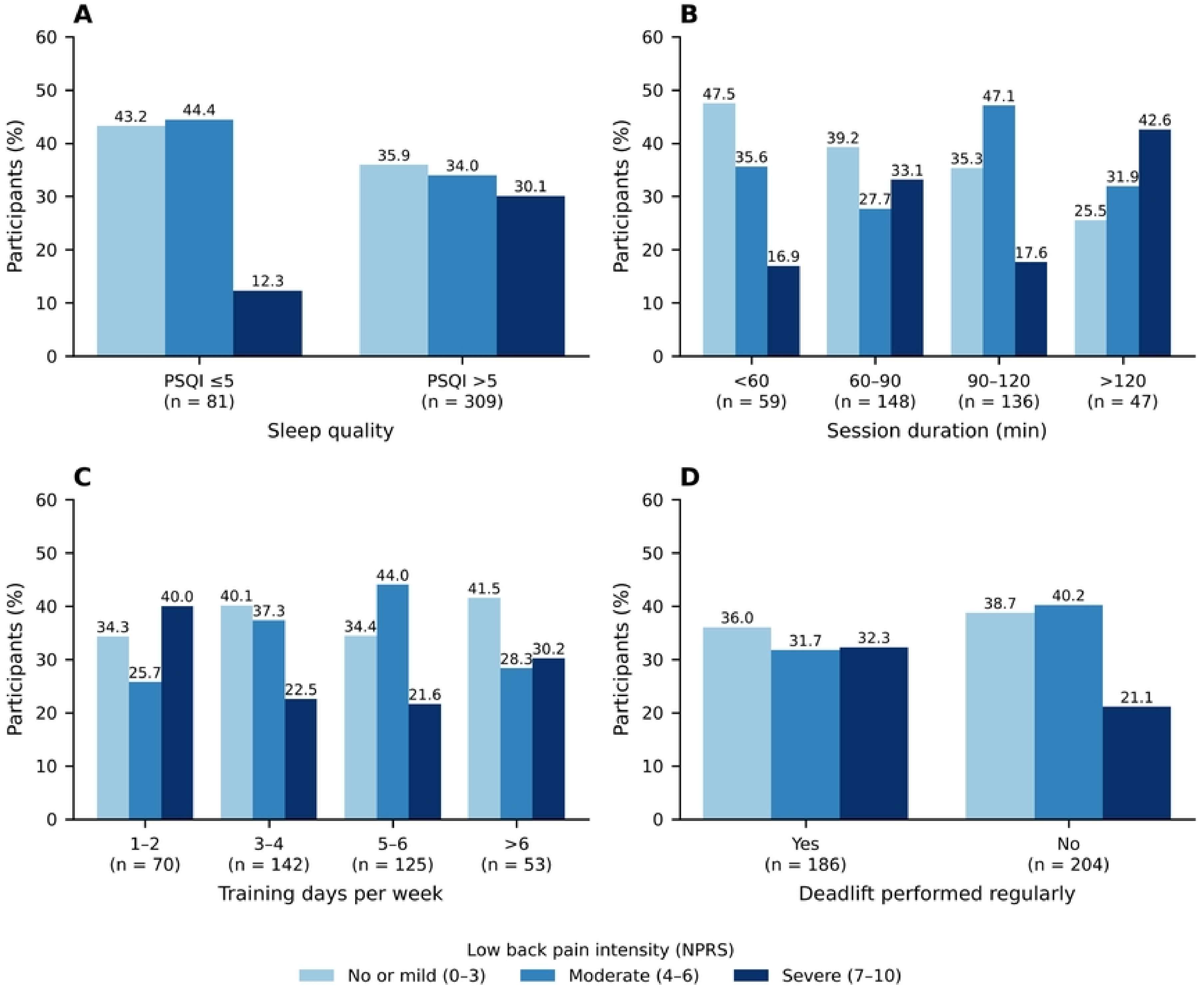
Low back pain intensity by sleep quality and training characteristics. Percentage of participants in each Numeric Pain Rating Scale category (no or mild, 0–3; moderate, 4–6; severe, 7–10) according to (A) sleep quality (Pittsburgh Sleep Quality Index global score ≤5, n = 81; >5, n = 309), (B) usual session duration, (C) weekly training frequency and (D) regular deadlift training (yes, n = 186; no, n = 204). Associations in panels A and B remained significant after false discovery rate correction; those in panels C and D did not.

**Table 3.**
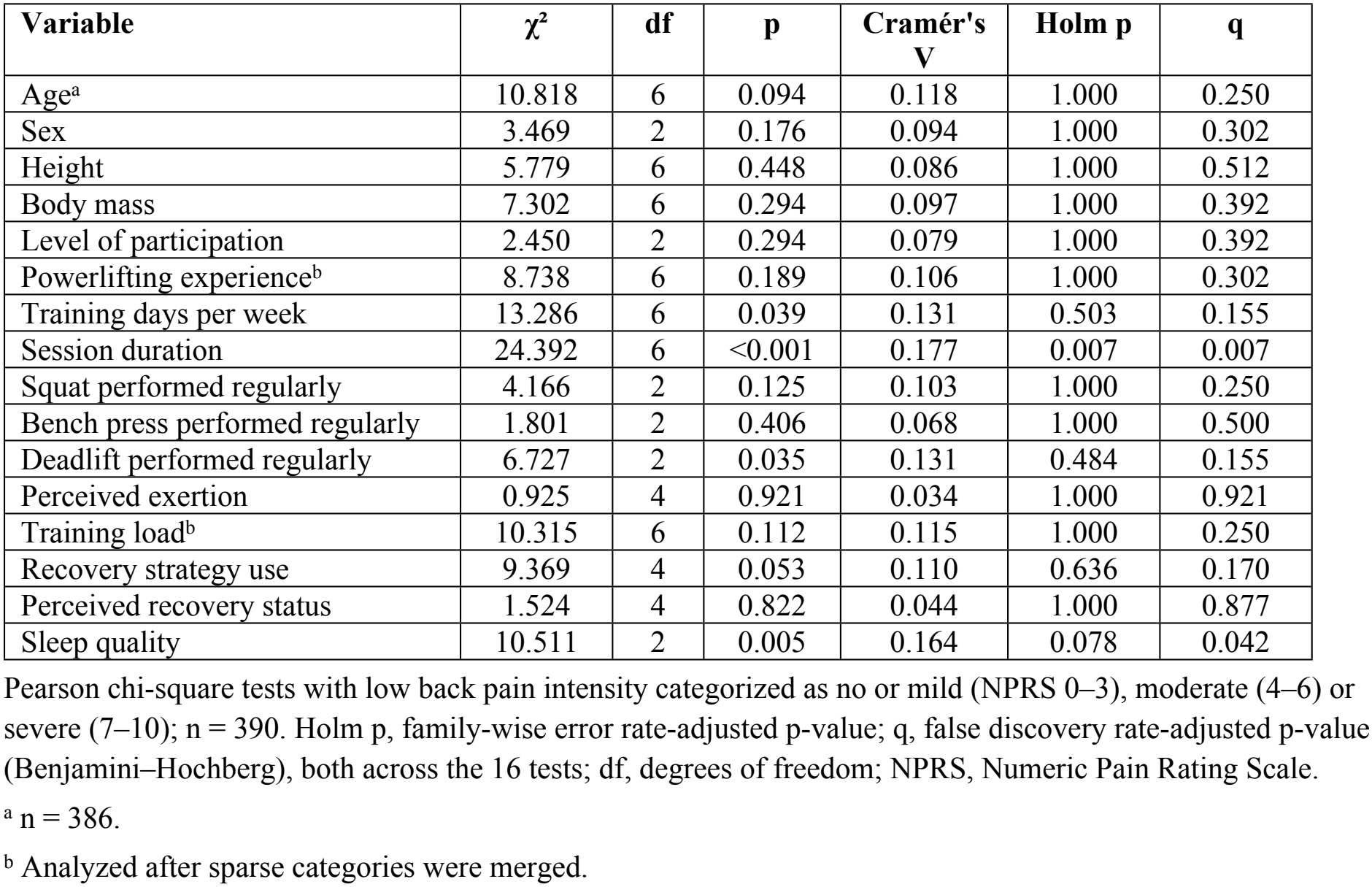
Associations between study variables and low back pain intensity.

| **Variable** | **χ<sup>2</sup>** | **df** | **p** | **Cramér's V** | **Holm p** | **q** |
|---|---|---|---|---|---|---|
| Age<sup>a</sup> | 10.818 | 6 | 0.094 | 0.118 | 1.000 | 0.250 |
| Sex | 3.469 | 2 | 0.176 | 0.094 | 1.000 | 0.302 |
| Height | 5.779 | 6 | 0.448 | 0.086 | 1.000 | 0.512 |
| Body mass | 7.302 | 6 | 0.294 | 0.097 | 1.000 | 0.392 |
| Level of participation | 2.450 | 2 | 0.294 | 0.079 | 1.000 | 0.392 |
| Powerlifting experience<sup>b</sup> | 8.738 | 6 | 0.189 | 0.106 | 1.000 | 0.302 |
| Training days per week | 13.286 | 6 | 0.039 | 0.131 | 0.503 | 0.155 |
| Session duration | 24.392 | 6 | <0.001 | 0.177 | 0.007 | 0.007 |
| Squat performed regularly | 4.166 | 2 | 0.125 | 0.103 | 1.000 | 0.250 |
| Bench press performed regularly | 1.801 | 2 | 0.406 | 0.068 | 1.000 | 0.500 |
| Deadlift performed regularly | 6.727 | 2 | 0.035 | 0.131 | 0.484 | 0.155 |
| Perceived exertion | 0.925 | 4 | 0.921 | 0.034 | 1.000 | 0.921 |
| Training load<sup>b</sup> | 10.315 | 6 | 0.112 | 0.115 | 1.000 | 0.250 |
| Recovery strategy use | 9.369 | 4 | 0.053 | 0.110 | 0.636 | 0.170 |
| Perceived recovery status | 1.524 | 4 | 0.822 | 0.044 | 1.000 | 0.877 |
| Sleep quality | 10.511 | 2 | 0.005 | 0.164 | 0.078 | 0.042 |

Pearson chi-square tests with low back pain intensity categorized as no or mild (NPRS 0–3), moderate (4–6) or severe (7–10); n = 390. Holm p, family-wise error rate-adjusted p-value; q, false discovery rate-adjusted p-value (Benjamini–Hochberg), both across the 16 tests; df, degrees of freedom; NPRS, Numeric Pain Rating Scale.
<sup>a</sup> n = 386.
<sup>b</sup> Analyzed after sparse categories were merged.

### Multiple-testing correction and sensitivity analysis

After false discovery rate correction, session duration (q = 0.007) and sleep quality (q = 0.042) remained significant, whereas training frequency (q = 0.155) and deadlift training (q = 0.155) did not (Table 3). Under the Holm procedure, only session duration remained significant (adjusted p = 0.007; sleep quality, adjusted p = 0.078). In the sensitivity analysis, sleep quality (p = 0.002– 0.008), session duration (p < 0.003) and deadlift training (p = 0.006–0.040) remained significant under every allocation of the 18 pain-free participants (19 allocations for binary exposures and 1,274–1,330 for four-level exposures), whereas training frequency did not (p = 0.0001–0.079).

### Non-significant associations

Recovery strategy use approached but did not reach significance (χ² = 9.369, df = 4, p = 0.053, V = 0.110). Perceived recovery status (p = 0.822), perceived exertion (p = 0.921) and calculated training load (χ² = 10.315, df = 6, p = 0.112) were not associated with pain intensity, and the proportion reporting severe pain ranged from 18.5% to 35.0% across load categories without a consistent gradient. Age, sex, height, body mass, level of participation, powerlifting experience, squat training and bench press training were not associated with pain intensity.

## Discussion

### Principal findings

In this sample of 390 recreational and competitive powerlifters, poor sleep quality was very common, and more than a quarter of participants reported severe LBP. Sleep quality and session duration were the only exposures associated with LBP intensity after correction for multiple testing, and both remained significant in the sensitivity analysis. Poor sleepers had about three times the odds of severe LBP. The associations with training frequency and regular deadlift training were nominal and should be regarded as exploratory. Recovery strategy use, perceived recovery, perceived exertion and calculated training load were not associated with pain. All associations were small.

### Sleep quality and low back pain

The association between poor sleep and more severe LBP is consistent with clinical cohorts in which sleep disturbance and back pain co-occur and change together [17,18], and with evidence that the relationship between sleep and spinal pain runs in both directions [16,19]. Prospective data also suggest that poorer sleep may predict higher future pain intensity and poorer recovery in people with LBP, although that evidence is of low certainty [20]. Because the data are cross-sectional, it is not possible to say whether poor sleep contributes to pain, pain disturbs sleep, or both reflect a common factor such as training stress or psychological load. The prevalence of poor sleep (79.2%) was high for a sample that excluded diagnosed sleep disorders and echoes concerns that athletes are particularly susceptible to inadequate sleep [14]. The PSQI threshold of >5 was developed in clinical and general populations, and its accuracy in strength athletes has not been established [29], which may partly explain the high proportion classified as poor sleepers.

### Training exposure and the deadlift

Session duration was associated with pain, but not in a dose–response pattern: severe pain was most common in sessions longer than 120 min, which is compatible with cumulative fatigue or higher training volume, yet sessions of 90–120 min had one of the lowest rates. The high proportion of severe pain among lifters training only 1–2 days per week may reflect reverse causation, because powerlifters with painful backs often reduce or modify training rather than stopping [8]; this association did not survive correction and was sensitive to the classification of pain-free participants. A deadlift association is biomechanically plausible given the lumbar extensor demand of the lift [5,10], but lumbopelvic movement control has not been shown to differ between powerlifters with and without LBP [11], and the association here was not robust to multiplicity correction. The absence of an association with calculated training load contrasts with evidence linking load to injury [3,21]. This likely reflects measurement: a single retrospective rating of average monthly intensity cannot capture week-to-week changes in load, which are the exposure most consistently linked to injury [13,22], and differs from the original session rating procedure [32,33].

### Clinical implications

The study set out to examine whether sleep, recovery and training exposure are associated with LBP in powerlifters, and its two robust findings, poor sleep and long sessions, both point to factors that clinicians can assess quickly and that are potentially modifiable. From a clinical perspective, incorporating brief sleep-quality screening, such as the PSQI, into the assessment of powerlifters presenting with LBP may help identify potentially modifiable factors that warrant further evaluation. A poor score could prompt a closer look at sleep timing, evening training and late stimulant use, and referral where a sleep disorder is suspected. Session length, rather than training frequency or calculated load alone, deserves attention when training history is reviewed, particularly when sessions regularly exceed 2 h. Because the deadlift association did not survive correction, the findings do not support removing any single lift; load and volume should be modified according to symptoms rather than by excluding a competition lift. The null findings are also informative: in this sample, how often lifters used recovery strategies such as massage, stretching or supplementation was not associated with pain, which argues against relying on passive recovery modalities in place of attention to sleep and training structure. None of these associations show that improving sleep or shortening sessions will reduce pain, and they should be tested in prospective and interventional studies before they inform prescription. The web-based questionnaire used here required no specialized equipment, achieved a completion rate of 99.5% and could be adopted for club-level screening.

### Strengths and limitations

Strengths of the study include a sample that exceeded the calculated minimum, the use of established instruments for sleep, recovery, exertion and pain, transparent reporting of all exposures tested, correction for multiple testing, and a sensitivity analysis for outcome misclassification. The study also has important limitations. The cross-sectional design precludes conclusions about temporality or causation, and all variables were self-reported, so recall and response bias are possible. Recruitment through gyms and social media in one Indian state produced a convenience sample that is unlikely to represent powerlifters elsewhere, a recognized weakness of web-based recruitment [38], and self-selection may have favored lifters with symptoms, which could partly explain why 95.4% reported LBP. The researcher-developed items had content review only, and the integrated questionnaire was not tested for reliability, usability or equivalence with paper administration. Level of participation was self-classified without a formal definition, and training history was self-reported and not verified, so some misclassification is likely. Pain-free respondents could not be separated from those with mild pain, and the composite all-three-lifts response was unusable; the sensitivity analysis indicates that the sleep, duration and deadlift results are robust to the first problem. The analysis was bivariate, so confounding by sex, age, training history, previous injury, psychological stress or lifting technique cannot be excluded; poor sleep and long sessions, for example, may share common causes. Finally, the multiple-testing correction, ORs and sensitivity analysis were added during manuscript preparation.

### Future research

Prospective cohort studies with repeated, session-level monitoring of training load, objective or diary-based sleep assessment and multivariable modeling are needed to establish whether poor sleep or particular training patterns precede the onset or worsening of LBP in powerlifters. Validated measures of LBP that capture its effect on training, together with clinical assessment protocols developed for powerlifters [39], would improve the precision of the outcome. Trials of sleep-focused or load-management interventions would then be the logical next step. A systematic review synthesizing the evidence on sleep, recovery practices and training load in relation to LBP across strength sports, including powerlifting, weightlifting and strongman, would help to establish how consistent these associations are and to identify the measures and study designs that future research should adopt.

## Conclusions

Poor sleep quality was common in recreational and competitive powerlifters, and poor sleep and longer training sessions were associated with more severe LBP, although all associations were small and cross-sectional. Weekly training frequency and regular deadlift training showed only nominal associations, and recovery strategy use, perceived recovery, perceived exertion and calculated training load were not associated with pain. Sleep screening may be a useful addition to the assessment of powerlifters with LBP, and prospective studies are needed to clarify the direction of these relationships.

## Data Availability

Data cannot be shared publicly because public release of individual-level responses was not covered by the participant consent or the ethics approval for this study. Data are available on reasonable request from the Institutional Scientific Review Board, SIMATS College of Physiotherapy, Saveetha Institute of Medical and Technical Sciences, Saveetha Nagar, Thandalam, Chennai 600128, Tamil Nadu, India, for researchers who meet the criteria for access to confidential data. The aggregate contingency tables underlying the main results are provided in S1 Table and the analysis script in S5 File.

## Acknowledgments

The authors thank the powerlifters, coaches and gym owners who took part in the study and supported recruitment.

## Author contributions

**Shruthi Manoharan:** Conceptualization, Methodology, Validation, Writing – original draft, Writing – review & editing. **Vinodhkumar Ramalingam:** Conceptualization, Methodology, Validation, Writing – original draft, Writing – review & editing. **Heera S:** Conceptualization, Methodology, Validation, Writing – original draft, Writing – review & editing. **Albert Anand Udhaya Kumar:** Conceptualization, Methodology, Validation, Writing – original draft, Writing – review & editing. **Watson Arulsingh:** Conceptualization, Methodology, Validation, Writing – original draft, Writing – review & editing. **Vanitha Jayakumar:** Conceptualization, Methodology, Validation, Writing – original draft, Writing – review & editing. All authors contributed equally and approved the final version.

## Supporting information

**S1 File. Questionnaire.** Content, response options and routing of each questionnaire item. Items from the Pittsburgh Sleep Quality Index and the Borg CR-10 scale are referenced rather than reproduced.

**S2 File. STROBE checklist.** Completed STROBE checklist for cross-sectional studies.

**S3 File. CHERRIES checklist.** Completed Checklist for Reporting Results of Internet E-Surveys.

**S4 File. Scoring rules and variable definitions.** Scoring of each instrument and data dictionary for all analysis variables.

**S5 File. Analysis script and output.** Python script that reproduces the chi-square tests, Cramér’s V, odds ratios, multiple-testing adjustments and sensitivity analysis from the aggregate contingency tables, with its output.

**S1 Table. Contingency tables for the main associations.** Numbers of participants in each low back pain intensity category by sleep quality, session duration, training frequency and deadlift training.

## Notes

### Competing Interest Statement

The authors have declared no competing interest.

### Author Declarations

Institutional Scientific Review Board (ISRB), SIMATS College of Physiotherapy, Saveetha Institute of Medical and Technical Sciences, Chennai, Tamil Nadu, India, gave ethical approval for this work (ISRB No. 026/10/2025/ISRB/UGSR/SCPT approved with modifications on 16 October 2025). The study was conducted in accordance with the Declaration of Helsinki. All participants were adults aged 18–40 years and provided written informed consent electronically before taking part no identifying information was collected.

